# Broadening the options for yellow fever confirmatory serology: head-to-head comparison of the microneutralization vs. plaque reduction neutralization test

**DOI:** 10.64898/2026.12.02.26369391

**Authors:** Zsὁfia Iglὁi, Babs Verstrepen, Corine Geurts van Kessel, Reina S. Sikkema, Koen Wijnans, Felicity Chandler, Marion Koopmans

## Abstract

Yellow fever (YF) remains a significant disease threat in regions of Africa and South America. While RT-qPCR is being introduced, serology remains a cornerstone of YF detection. The plaque reduction neutralization test (PRNT) serves as gold standard but, while reliable, is labour-intensive and complex. In addition, there is no agreed standardised protocol reducing comparability of results between studies and laboratories.

We optimized and compared a PRNT90/80/50 and a cytopathic effect (CPE) based micro-neutralization test (micro-NT). For clinical sensitivity, sera from three naturally infected patients (n=8), sera from blood donors (n=8), and sequential serum samples from vaccinees pre- and post-vaccination (n=13 pre and n=29 post) were used. To assess specificity and cross-reactivity, patient sera following infection with related orthoflaviviruses, chikungunya and sera from patients with common clinical viral infection were used (n=47). Dry blood spots (DBS), from a subset of vaccinees, pre- and post-vaccination, stored on proteinsaver cards were also tested as an alternative sample type.

Although titers measured with micro-NT generally were lower than those measured by PRNT, similar diagnostic performance was observed for micro-NT and the most stringent cut-off for PRNT (PRNT90). DBS extracts had similar levels of magnitude neutralizing antibodies compared to serum, using PRNT, even after years in storage at -80C.

Our head-to-head comparison shows that micro-NT is a valid alternative for the serological confirmation of YF and could serve as another gold standard neutralization test for YFV. DBS is a stable specimen that shows promise for YF serological testing and should be investigated further.

## 1. Introduction

Yellow fever virus (YFV) is a member of the *Orthoflavivirus* genus [1, 2], was imported to the Western Hemisphere on slave ships from West Africa around the 1600s [3]. Today, YFV is endemic across 47 countries in tropical and subtropical areas of Africa and South America, where it has the potential to trigger widespread epidemics with severe disease in a small percentage of infected persons [4] and poses the risk of exportation of the disease to YFV free countries by infected travellers [5].

YFV is characterized by distinct transmission cycles, including a sylvatic cycle, where the virus circulates between forest-dwelling mosquitoes and non-human primates, and an urban cycle, with humans as the primary hosts [6]. The involvement of wildlife in transmission makes complete eradication of YFV essentially impossible [4, 7, 8]. Despite concerted vaccination and eradication efforts [9], yellow fever continues to impose a significant global health burden, with an estimated 67,000–173,000 severe cases and 31,000–82,000 deaths occurring annually [2].

In 2023, a new WHO laboratory manual for Yellow Fever (YF) was published after nearly 20 years [4]. Diagnosis of a case relies either on initial detection of YFV specific IgM antibodies (by either enzyme-linked immunosorbent assay [ELISA], lateral flow rapid test, immunofluorescence), or of virus isolation or viral RNA detection by immunohistochemistry (IHC) or reverse transcriptase-polymerase chain reaction (RT-qPCR) [4]. However, as viremia generally is short-lived, confirmatory diagnosis most often relies on serological tests. Serological confirmation can be complicated due to the presence of cross-reactive antibodies to related orthoflaviviruses from exposure to infections or vaccines. No current test can differentiate between vaccination-induced and infection-induced antibodies, and vaccination history is often unknown. Despite these shortcomings, serological testing of YF infections is still the gold standard method and is commonly used in the African region also due to the observed late care-seeking of African patients compared to S. America, which probably contributes to samples being unsuitable for PCR [4].

Virus neutralization tests are the most specific serological tests for confirming orthoflavivirus infections after the viremic phase when molecular methods cannot be used anymore. These tests vary widely in methodology, but the impact of these variations has not been systematically studied. For YFV, the plaque reduction neutralization test (PRNT) is currently considered the gold standard and a titer higher than 10 is considered protective [9]. PRNT titer reporting is not standardised (either in vaccine efficacy studies or in diagnostic laboratories) and may reflect 50 or 80 or 90 percent reduction in virus activity. In addition, the PRNT is a laborious and specialist method that requires advanced laboratory infrastructure and capabilities. For other *Orthoflaviviruses* like Dengue virus [10], Zika virus [11], Japanese encephalitis virus [12] and West Nile virus [13] other formats (referred to as microneutralization (micro-NT) or serum neutralization test) showed comparable results to PRNT. Micro-NT offers advantages over PRNT including higher throughput by using 96-well plate vs. 6 or 24 well plate format that are often used for PRNT, lower sample volume, reduced hands-on time (as overlay is not necessary), and easier read out.

Sample transportation remains a significant challenge in many YF endemic regions and virus neutralization tests typically require serum samples [4]. An easy and cost-effective method for collecting and stabilizing specimens without the need for processing or cold-chain transport would be highly beneficial. Whatman FTA cards have been successfully used to preserve YF RNA for PCR, demonstrating good stability over time and at temperatures up to 37°C [14], but costly in comparison with other filter papers. However, there is limited information regarding the use of filter paper for YF virus neutralization [15]. This method has been successfully applied for other viruses, such as SARS-CoV-2, Usutu virus [16] and rabies, for various purposes [17, 18].

Here we describe our findings about the optimization, validation and the head-to-head comparison of PRNT and micro-NT for YFV. We also included a pilot comparison between serum testing and the use of dry blood spots (DBS) using PRNT, as sample storage and stability in low resource settings are important considerations for practical application, and DBS are considered an excellent alternative sample type.

## 2. Material and Methods

### 2.1 Samples to evaluate sensitivity and specificity

A panel of samples was assembled either using residual patient materials from clinical virology or from vaccinees in our travel clinic, in accordance with Medical Ethical approvals for biobanking (the RestPlus study for clinical virology, protocol number MEC-2022-0675 and the COVA study under protocol MEC-2014-398). The panel contained sera from three YFV infected patients (n=8, multiple timepoints), population sera from the bloodbank (n=8, assumed negative) and 13 YFV vaccinated individuals (pre- and post vaccination, multiple timepoints, all immunocompetent); clinical residual sera from persons with evidence of infection with related viruses, Dengue virus [DENV] n=10, Zika virus [ZIKV] n=7, Japanese encephalitis virus [JEV] samples and the international standard JEV serum, n=5, Tick borne encephalitis virus [TBEV] n=5; serum from persons with evidence of infection with unrelated but often co-circulating arbovirus, Chikungunya virus [CHIKV] n=4, and sera from a standard cross reactivity panel containing often crossreacting samples (serum with high IgM titers) Epstein Barr virus [EBV] n=4 and Cytomegalo virus [CMV] n=4) were obtained; (West Nile virus [WNV] n=5, Usutu virus [USUV] n=3. Details of the sample list can be found in Supplementary Table S1. All patient samples were tested and confirmed following the in-house diagnostic algorithm. For the YF positive control, the anti-YF standard serum containing 143 International Units (IU)/mL (NIBSC-WHO Reference Reagent, The 1st International Reference Preparation for Anti-Yellow Fever Serum, Monkey. NIBSC code: YF) was used.

### 2.2 Yellow fever virus strain-17D 204 cultivation and titration

YFV 17D-204 virus strain was ordered from NIBSC (WHO International Standard First International Standard for Yellow Fever Vaccine NIBSC code: 99/616). Virus was cultured as follows: cell culture media was removed from a T175cm^2^ cell culture flask containing confluent layer of Vero cells (ATCC-CCL-81) and washed 2x with PBS. An MOI=0.1 was prepared in 10 ml supplemented Dulbecco’s modified eagle’s medium (DMEM with Penicillin/streptomycin, HEPES, NaHCO_3_) containing 0% Foetal Bovine Serum (FBS). This was added to the cells and incubated for 1h at 37°C, 5% CO₂. After 1 hour, virus was removed and 30ml of supplemented DMEM containing 3% FBS was added and incubated for 5-6 days, using the same conditions as described above, depending on the level of cytopathic effect (CPE) observed. Cells were scraped with a cell scraper and centrifuged for 5 minutes at 3000pm prior to freezing the supernatant at -80°C in 1:1 DMEM:FBS and 10% Dimethyl sulfoxide (DMSO).

The virus stock for micro-NT was titrated by performing a 10-fold dilution series in a flat bottom 96 well plate using the same infection and cultivation procedures as described above. CPE was scored as present/absent, and the Spearman-Karber method is used to calculate TCID50/ml. For PRNT a 2-fold dilution series was caried out in duplicate in 24 well flat bottom plates using the conditions and staining described in Methods 2.5 and 2.6. PFU/ml was calculates combining average titer and the original input volume.

### 2.3 Optimization of micro-NT and PRNT

A comparison of published protocols showed that published studies using micro-NT methods were not standardised with regards to the cell lines used (Vero [19] vs. porcine kidney stable (PS) cells [20]), the concentration of FBS used throughout the procedure [9], the use of cell suspension [21] [19] vs. monolayer[22], and whether serum+virus mix was removed prior to the multi-day incubation [23].

Similarly, for PRNT optimization, the different sources of Vero cells, PS cells, two types of overlays (Avicel [24] and methylcellulose [25]) and two different incubation times (5 or 7 days) were tested. The 1st International Reference Preparation for Anti-Yellow Fever Serum was used as a characterised positive serum.

### 2.4 Micro-neutralization test (Micro-NT)

The virus and the materials used (including the controls and the titration) were the same as described already above. For micro-NT, Vero cells (ATCC-CCL-81) were seeded in flat bottom 96 well plate. Heat inactivated sera (1 hour at 57°C) were diluted in 2-fold dilution series, in duplicate, in 0% FBS DMEM, starting at 1:8; end point dependent on the layout of the 96 well plate (1:1024 or higher). Virus was diluted to 100 TCID50/ml concentration and was added 1:1 to the serum dilution. After incubating for 1h at 37°C, 5% CO₂, 100ul of the virus/serum mixture was added onto the cells in the 96-well plate and incubated for 1h at 37°C, 5% CO2. The mixture was then replaced by DMEM supplemented with 3% FBS and incubated for 4-5 days at 37°C, 5% CO₂, until clear CPE was visible. CPE was read by microscope and naked eye without staining. Micro-NT geometric mean titers were calculated from the average of the two repeats. Based on the format of the method and the results from the validation, results were considered positive with a NT titer >=16.

### 2.5 Plaque reduction neutralization test (PRNT)

Following optimization, Vero cells were chosen for PRNT. YFV PRNT was done as follows: Vero cells (ATCC-CCL-81) were seeded in 24 well plates 1 day prior to reaching 90% confluence. Heat inactivated serum (1 hour at 57°C) was serially diluted starting at 1:8 in supplemented DMEM containing 0% FBS and mixed 1:1 with 250 PFU YFV/well. Samples were tested in duplicates. As controls, a serum with neutralizing antibodies (NIBSC-WHO Reference Reagent, The 1st International Reference Preparation for Anti-Yellow Fever Serum, Monkey. NIBSC code: YF), a non-neutralizing serum (negative control, in-house serum) and cell control (no virus or serum added) were included in the test. Each test also included a back titration of the virus stock. The titers of the positive controls were registered over time for quality control purposes. After incubating for 1h at 37°C, 5% CO₂, the virus/serum mixture was added onto the cells. Following another incubation period of 1h at 37°C, 5% CO₂, the mixture was replaced by 1ml methylcellulose overlay (MC, Merck Life Science NV, 94378-100G). Before use, the stock 2% MC solution (dissolved in water and autoclaved) was diluted 1:1 with 2X DMEM containing 6% FBS (Millipore, SLM-202-B) to obtain a final concentration of 1% MC and 3% FBS. Plates were cellophane wrapped and incubated at 37°C, 5% CO₂ without moving them to preserve plaque integrity. After 5 days, the overlay was removed and washed twice with PBS.

### 2.6 PRNT staining protocol

Staining protocol was performed as described earlier [26] with small modifications. Briefly, wells were fixed with ice-cold 1:1 methanol:aceton for 10 mins. Triton-X in PBS (0.5%) was used to permeabilize cells for 10mins at 37°C. As primary antibody, monoclonal mouse IgG2a Yellow Fever Antibody (Santa Cruz Biotechnology, SC-58083) in 1:100 dilution was added in Triton-X-PBS and incubated for 1 hour at 37°C. Followed by 2x washes with PBS and the secondary antibody, a Goat Anti-Mouse IgG-HRP conjugate (ThermoFisher, 62-6520) 1:1000 for 1 hour at 37°C. After 2x washes with PBS, approximately 300ul TrueBlue^TM^ Peroxidase Substrate was added (Lucron Bio, KPL-507802)/well and incubated in the dark for 10-30 minutes. Once the plaques were visible by eye, the wells were rinsed with water to stop the reaction. After drying, the plaques were counted either by eye or by a CTL-scanner. PRNT90/80/50 titers were calculated compared to the negative control. A NT titer >=16 for PRNT was considered positive (and this is the first dilution); titer 10 is considered the cutoff for protection [9]. PRNT90/80/50 were calculated by taking the mean PFU of the two repeats multiplied by the dilution factor and adjusting the well volume to PFU/ml as described earlier [27]. Titers were also calculated to international unites (IU) as described before.

### 2.7 Validation of micro-NT and PRNT

Validation included intra- and inter-assay variability, clinical sensitivity and specificity and cross reactivity testing. The intra- and inter-assay variability was assessed by using multiple dilutions and dilution series of the anti-YF standard serum generated the on the same day and same plate and over time by multiple users, Coefficient of Variation (CV) was calculated.

Sensitivity was assessed by using a serum panel from naturally infected or vaccinated individuals (pre-and post-vaccination) (for details see Methods 2.1); cross reactivity was measured by testing a large panel of clinical residual material (sera) from patients with confirmed infections with related viruses or viruses causing similar symptoms or known to cause serological cross-reaction (for details see Methods 2.1).

### 2.8 Collection and processing of dry blood spots

Dry blood spots (DBS) were prepared directly from freshly drawn EDTA-blood from participants in the vaccination study (COVA study) using a syringe, adding one big drop to fill the pre-drawn circle (approx. 100 ul) onto Whatman Protein saver cards 903 (WHAT10531018). Cards were dried overnight at 37°C and stored long-term at -80°C in light and humidity proof bags with a desiccant.

To extract serum from DBSs, a puncher with a diameter of 12.7mm was used to cover the whole spot. Four circles were punched from 1 card and placed in a microtube or a 6-well plate. A volume of 26µl serum/punched circle was assumed. 520µl PBS + 2% FBS was added to the vials containing the 4 circles. This was then incubated overnight on a shaker at +4°C. Next morning the eluate was transferred to microtubes using a plastic syringe to squeeze out the maximum volume of eluate [18]. Samples were heat inactivated before use (1 hour at 56°C). Input volume for micro-NT or PRNT was as per protocol.

## 3. Results

### 3.1 Optimization of micro-NT and PRNT

Micro-NT optimization focused on the differences outlined in the *Methods section 2.3*. Using passage controlled, Vero cell stock at early passage number as a monolayer, without FBS during the infection step and complete removal prior to multi-day incubation, yielded the highest neutralization titers (compared to expected using the YF IS serum) and the most stable virus control titers (based on the 100TCID50/ml input back titration) (Figure 1). When cells were applied as a suspension, lower neutralization titers and higher virus titers were observed, compared to other methods, regardless of the cell line. The presence of FBS throughout the procedure resulted in lower neutralization titers, while comparable but variable virus titers were achieved. If the serum-virus mix was not removed before multi-day incubation, consistently lower neutralization titers and variable virus titers were recorded. Notably, PS cells, independent of the method used, but not statistically significantly, exhibited higher virus titers and lower neutralization titers compared to Vero cells as measured by backtitration of the input.

**Figure 1.**
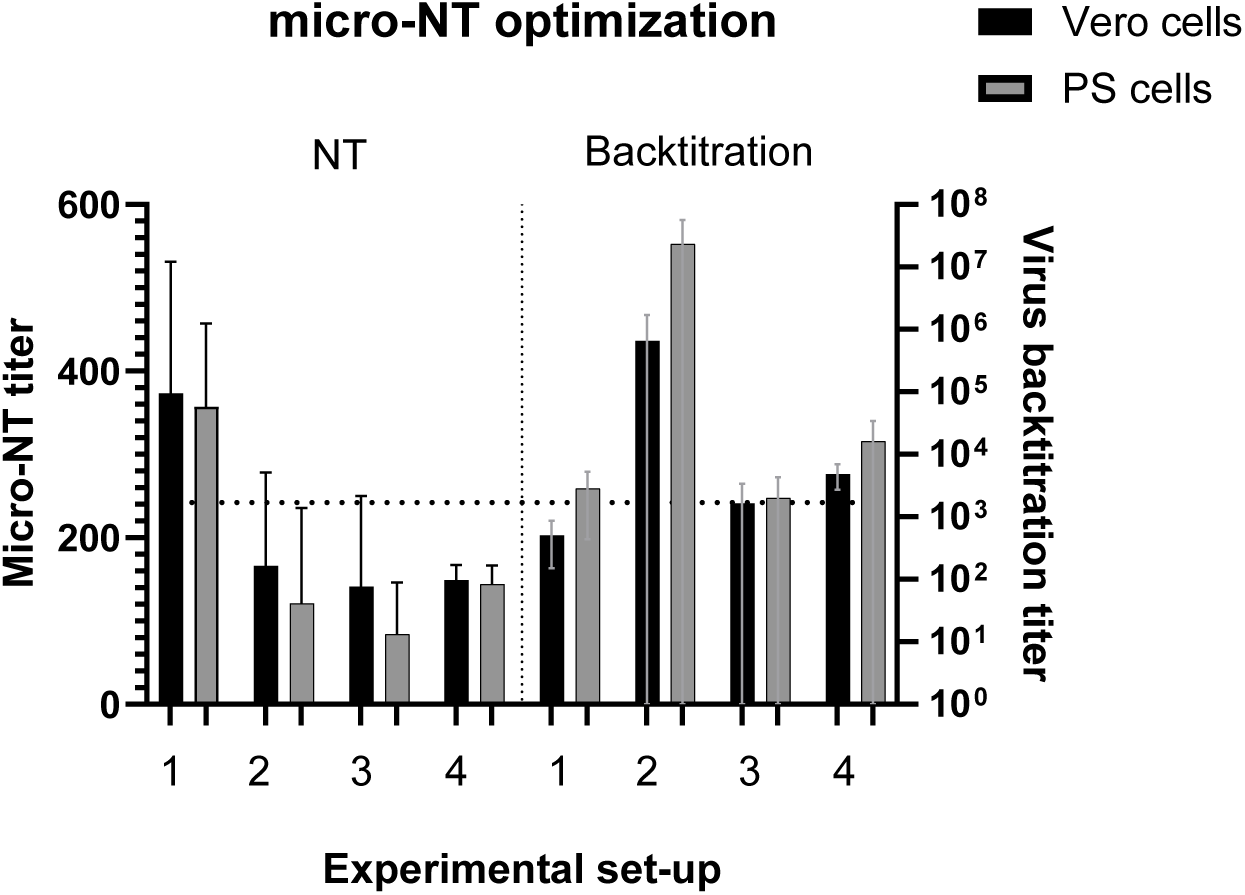
Effect of using different cell lines and method variations on the micro-NT results and virus titers. Four main methods were distilled from a literature search and tested with micro-NT using the YF international standard (officially stated to yield 143 IU/mL when reconstituted in 1 mL of water and exhibits a PRNT_90_ neutralizing antibody titer of 1280; we have diluted it in 2ml water in order to save material thus expected titer is around 512). The dotted line represents the virus input. 1. Cell monolayer, 0% FBS during incubation, sera+virus removed 2. Cell suspension, 0% FBS during incubation, sera+virus removed 3. Cell monolayer, 3% FBS during incubation, sera+virus removed 4. Cell monolayer, 0% FBS, sera + virus left on

For PRNT the same phenomenon was observed as with micro-NT when using PS cells (data not shown). We consistently got good results with 1% methylcellulose overlay and found it easy to prepare and use, therefore this part of the optimisation wasn’t pursued further.

### 3.2 Validation of micro-NT and PRNT: Intra- and inter-assay variability, clinical sensitivity and specificity

The CV% of the intra-assay variability of titers ranged from 0% to 50% *i.e.* for both assays up to 2-fold difference of the readout of duplicate/repeat samples were observed (based on 4 and 15 duplicate repeats for PRNT and micro-NT), which is considered non-significant in neutralisation assays using two-fold dilution series. The CV% of the inter-assay variability of titers for the micro-NT was 21% (based on 15 duplicate samples); for PRNT it was calculated from the continuously measured positive control data as part of quality control, which fluctuated over the past two years (since introduction of PRNT at diagnostics) and is stable now at 20% (based on 11 duplicate samples).

In seven out of eight sera from 3 RT-qPCR confirmed, naturally infected patients, YF specific neutralization, above the set threshold, was detected with all methods; the negative sample was an early sample (9 days post symptom onset) before the expected 14 days post-onset seroconversion thus low titers with all methods are not unexpected. As controls, pooled sera from bloodbank were used, some of which showed neutralisation (Figure 2A).

**Figure 2.**
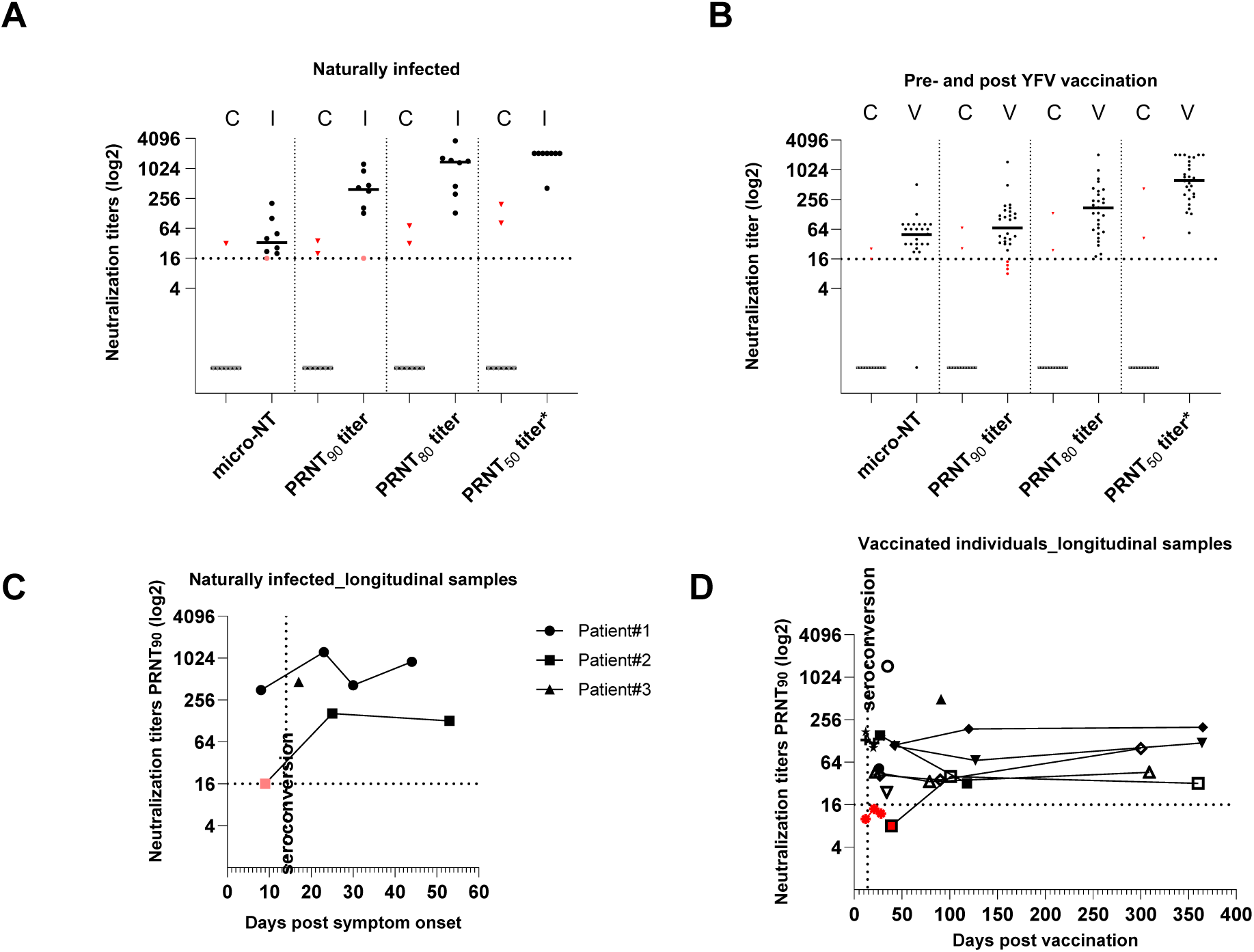
Neutralization titers determined by micro-NT and PRNT90/80/50 from, Figure 2A, naturally infected or 2B, vaccinated immunocompetent individuals; C-controls, I-infected, V-vaccinated. PRNT_50_ values are represented at the maximum 2048 titer for data completeness but some of these values are >2048. Dotted line is set at 16, which is the cut-off. Datapoints in red are below set detection treshold. Figure 2C and D, PRNT_90_ titers (for simplicity only one method was chosen to be displayed) kinetics from individuals over-time. Figure 2C. Three naturally infected patients-time since symptom onset; Figure 2D. 13 vacinees-days since vaccination. Note: sample set contains mixed serial and individual data points. Day 14 is the accepted time of seroconversion (dotted vertical line). Symbols in red are samples unexpectedly above or below treshhold. Pink symbols represent treshhold values.

In total 29 samples from 13 subjects were tested after YF vaccination and 13 sera pre-YF vaccination. 2/13 pre-vaccination sera showed low/medium YFV neutralization by all methods without evidence (i.e., in clinical or study records) of previous YF or related orthoflavivirus vaccination or infection. From the vaccinees panel, up to four samples had antibody titers below the cut off with at least one assay/calculation method (Figure 2B). Overall sensitivity for both infected and vaccinees were micro-NT 97%, PRNT_90_ 89%, PRNT_80_ 97%, PRNT_50_ 100%). Antibody titers were lower than titers in post infection sera, but this is not due to later sampling time (Figure 2C and D).

Two and two samples from either the blood bank or pre-vaccination samples showed neutralisation with most methods (micro-NT n=1 and 2). Overall crossreactivity specificities ranged from 95% (micro-NT), 87% (PRNT_90_) to 76% (PRNT_80_) and 72% (PRNT_50_) which was particularly caused by cross reactivity from flavivirus exposed persons (Figure 3A). Sera collected after WNV, USUV and TBEV infection or vaccination all tested negative, but we did see neutralization from sera after infection with CHIKV and the orthoflaviviruses like DENV, ZIKV and JEV (Figure 3B to E). No cross-reactivity was detected with the international standard sera of JEV but PRNT_50_ detected neutralization with ZIKA international standard.

**Figure 3.**
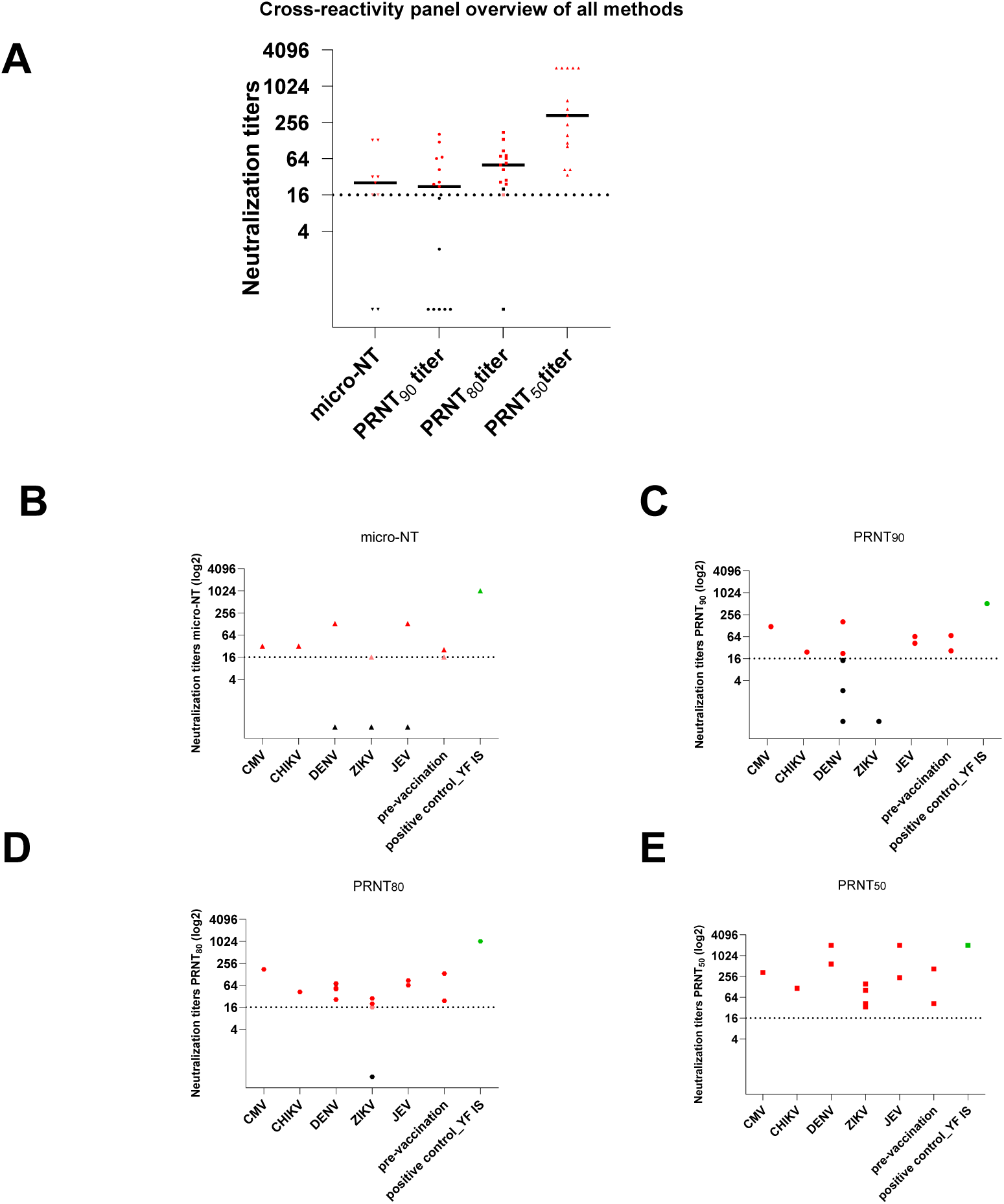
Crossreactivity panel. Neutralization titers determined by each methods Figure 3A and Figures 3B-E, specifics of the crossreacting samples and magnitude of titers measured with each methods in comparison to the YF internation standard serum (positive controls YF IS). Samples above the treshhold per respective test are shown in red, borderlines are labelled pink, the YF IS is labelled green.

### 3.3 Dry blood spots as stable specimen

Thirteen whole blood samples (two pre-vaccination and eleven post-vaccination samples from six immunocompetent individuals at various timepoints) were stored on protein saver cards i.e., dry blood spots (DBS). Following sample extraction as outlined in Methods (*Section 2.4*), they were tested using PRNT and corresponding serum samples were tested alongside to check for sample stability. Neutralisation titers of the serum, using PRNT and micro-NT were available from earlier; due to volume restriction, the DBS samples were not tested with micro-NT.

As expected, no neutralization was detected in the pre-vaccination DBS and serum samples (Table 1). In contrast, YF specific neutralization was detected in all post-vaccination samples. While titer variations between testing moment are present, importantly, with one exception, the range of neutralization titers of DBS correspond with the original serum titers and/or the titers measured while testing in parallel with the DBS (samples were tested up till dilution of 1: 32).

**Table 1.** Results of neutralization tests (PRNT_90/80/50_) of a selection of samples stored both as serum and as DBS. Corresponding serum was tested paralell with DBS extracted serum and values compared to original serum neutralization testing performed both by PRNT and micro-NT.

| **Vaccinee #** | **Sample #** | **Days post vaccination** | **Titer of serum, original testing (PRNT<sub>90</sub>)** | **Titer of serum, original testing (micro-NT)** | **Titer of DBS (PRNT<sub>50</sub>)** | **Titer of DBS (PRNT<sub>80</sub>)** | **Titer of DBS (PRNT<sub>90</sub>)** |
|---|---|---|---|---|---|---|---|
| **# 1** | **1** | 127 | 68 | 32 | >32<br>x<br>x |  |  |
|  | **2** | 364 | 120 | 22 |  |  |  |
| **# 2** | **3** | 365 | 200 | 64 |  |  |  |
| **# 3** | **4** | 101 | 40 | 50 |  |  |  |
|  | **5** | 360 | 32 | 50 |  |  |  |
| **# 4** | **6** | 79 | 34 | 50 |  |  |  |
|  | **7** | 309 | 46 | 32 |  |  |  |
| **# 5** | **8** | 0 (control) | <16 | <16 |  |  |  |
|  | **9** | 34 | 24 | 64 |  |  |  |
| **# 6** | **10** | 0 (control) | <16 | <16 |  |  |  |
|  | **11** | 27 | 42 | 128 |  |  |  |
|  | **12** | 90 | 36 | 32 |  |  |  |
|  | **13** | 300 | 100 | 80 |  |  | >=10 |

## 4. Discussion

Serosurveillance and diagnostic testing are crucial pillars for measuring and preventing YFV infections in endemic areas, as it provides valuable information about the number of susceptible individuals in the population and can detect outbreaks. Diagnosis of YF is expected to get more complex in the future with continuously extending geographical range of related and cross-reactive viruses and with multiple vaccines of related orthoflaviviruses already on the market or in development. Until new technologies or very specific multiplex approaches are developed, the virus neutralization test will remain the most specific serological method to confirm past viral infection. This test can take various forms, from traditional setups using live virus to pseudovirus, with results read via simple visual inspection, microscopy, or various staining methods. Each method has its advantages and disadvantages; we advocate for realistic solutions and logistically sustainable tests and sample types.

We have presented the results of an extensive optimization, validation and head-to-head comparison of two classical neutralization methods: micro-NT and PRNT90/80/50. Regarding the optimization of the method set-up, our observations highlight the importance of standardisation of methods amongst regional reference laboratories or other laboratories where confirmatory testing is carried out. Direct comparison of neautralisation results is not feasible due to the high level of variables including the high genetic variability of cell lines however, establishing guidelines with recommended do’s and don’ts and using standardised protocols can help to harmonise worflows and comparability. Ease of use and using less consumables should also be guiding principles. The Dengue PRNT guidline is also emphasizing the need for standardization of various parts of the method [28].

PRNT and micro-NT produced similar results, although specificity was lower for PRNT_50_ and sensitivity higher. There is no established consensus but typically, PRNT_50_ (and sometimes PRNT_80_) is employed for serosurveillance in regions without co-circulating orthoflaviviruses and to determine post-vaccination titers [29], which is supported by our observations. PRNT_80_, though less common, is also utilized for assessing protective titers post-vaccination [29]. The more stringent PRNT_90_ cut-off is used in highly endemic areas. This fact highlights the dire need for harmonisation of reporting format for various purposes across the laboratories. Our results do indicate that micro-NT is a viable alternative to detect YF neutralization in areas with and without co-circulating orthoflaviviruses as results demonstrating a strong correlation with both PRNT_90_ and PRNT_50_. Micro-NT is easier and faster to set up, simpler to read out, and requires less specialized laboratory equipment compared to PRNT. Consequently, micro-NT presents an attractive option for assessing the YF neutralization of serum for diagnostic purposes although both assays showed considerable cross reactivity, particularly with orthoflaviviruses of the dengue virus serogroup (including Zika). Therefore, the positive predictive value of both assays will be rather low in areas endemic for these viruses, except during high prevalence situations, for instance during YF outbreaks. The value of molecular detection when possible or serological differential diagnostics for cross-reacting viruses is thus high. We observed generally lower micro-NT titers compared PRNT_90,_ this was more pronounced in the naturally infected group. One explanation for this could be that micro-NT measures all or nothing i.e., 100% or 0% neutralisation which might contribute to this ifference. Another explanation can be that however, YF has one serotype, the strains causing the infection in the patients compared to the vaccine strain, which was used in the neutralisation were different, this was described before [30].

As stated in the article title, we set out to simplify and harmonize the options for YF confirmatory serology, which also includes considerations for other suitable sample types. Our study shows promising preliminary results for the use of dried blood spots (DBS) in YF PRNT. Sample transportation is extremely costly and given the current financial constraints, having a suitable but cheaper alternative is imperative to maintain testing coverage. Further extended studies are necessary to compare the performance of DBS with serum and plasma both from capillary and venous blood, particularly under relevant storage conditions, such as room temperature and higher, over extended periods in relevant endemic settings.

### Conclusion and recommendations

Micro-NT has comparable sensitivity and specificity to PRNT_90,_ it is simpler and requires less hands-on time. Following a side-by-side run with PRNT for the typical differential diagnostic viruses ie dengue 1-4, West Nile virus and Zika virus, at a Regional Reference Laboratories (RRL) to validate the use scenario, we advocate for the endorsement of micro-NT by WHO as a gold-standard method, besides PRNT, for the measurement of YF neutralization titers. However, given the continued issues with assay specific in orthoflavivirus endemic regions, urgent investments are needed to develop more discriminatory serological assays.

## Data Availability

All data produced in the present study are available upon reasonable request to the authors

## Acknowledgement

We would like to thank the Eliminate Yellow fever Epidemics (EYE) laboratory working group for discussions on the protocols developed for this study.

## Funding

No specific funding was used for this project.

## Conflict of interest

None

---

**Supplementary Table S1.** Table containing overview information of all tested samples (separate excel sheet).

**Supplementary Figure S1.**
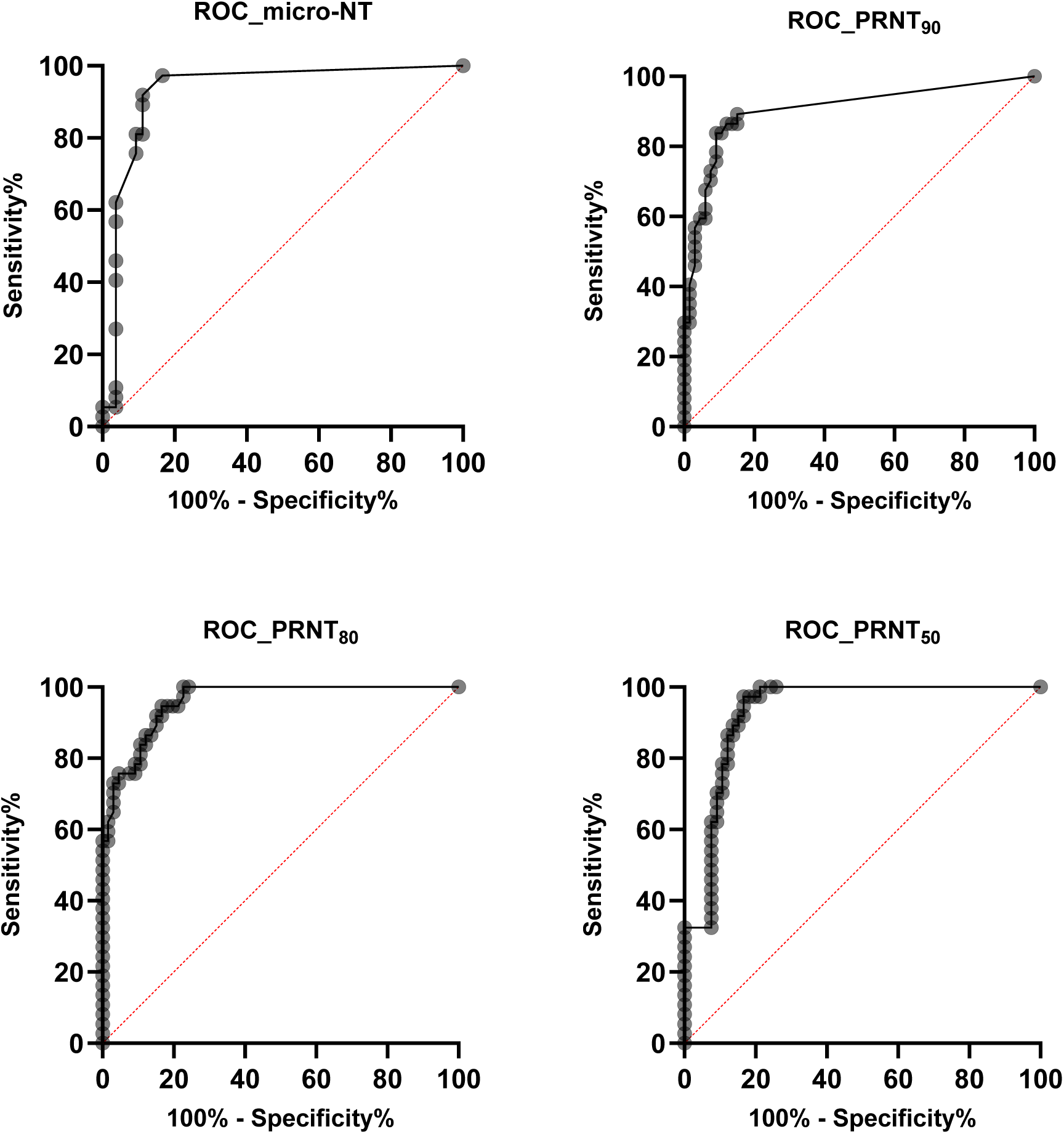
ROC (Receiver Operted Characteristics) curves. Figure S1 A to D micro-NT and PRNT90/80/50 data plotted using ROC analysis. All data was used to generate the curves *i.e*. naturally infected, vacinees as positive data and pre-vaccinated, non-infected and crossreactivity panel as controls.

## Notes

### Competing Interest Statement

The authors have declared no competing interest.

### Author Declarations

Erasmus MC ethical committee granted full approval for the use of all materials. These are also stated in the relevant section of the manuscript.

## References

1. (ICTV). Family: Flaviviridae. 2024 [cited 2024 16-04-2024]; Available from: https://ictv.global/report/chapter/flaviviridae/flaviviridae/orthoflavivirus.

2. WHO. Yellow fever. 2023 31 May 2023 [cited 2023 14-08-2023]; Available from: https://www.who.int/news-room/fact-sheets/detail/yellow-fever.

3. CDC. The History of Yellow Fever. [cited 2024 16-04-2024]; Available from: https://www.cdc.gov/yellowfever/resources/training/mod-1/files-b/History_Yellow_Fever_document.pdf.

4. WHO. Laboratory manual for yellow fever. 2024 25-01-2024 [cited 2024 19-04-2024]; Available from: https://www.who.int/publications/i/item/9789240084476.

5. (ECDC), E.C.f.D.P.a.C., Yellow fever-Annual Epidemiological Report for 2019. 2019.

6. Monath, T.P. and P.F. Vasconcelos, Yellow fever. J Clin Virol, 2015. 64: p. 160–73.

7. Norrby, E., Yellow fever and Max Theiler: the only Nobel Prize for a virus vaccine. J Exp Med, 2007. 204(12): p. 2779–84.

8. Frierson, J.G., The yellow fever vaccine: a history. Yale J Biol Med, 2010. 83(2): p. 77–85.

9. Niedrig, M., et al., Assessment of IgG antibodies against yellow fever virus after vaccination with 17D by different assays: neutralization test, haemagglutination inhibition test, immunofluorescence assay and ELISA. Tropical Medicine & International Health, 1999. 4(12): p. 867–871.

10. Putnak, J.R., et al., Comparative evaluation of three assays for measurement of dengue virus neutralizing antibodies. Am J Trop Med Hyg, 2008. 79(1): p. 115–22.

11. Nurtop, E., et al., Combination of ELISA screening and seroneutralisation tests to expedite Zika virus seroprevalence studies. Virol J, 2018. 15(1): p. 192.

12. Gupta, B.P., et al. Comparison of CPE NT and PRNT assays for estimating Neutralizing antibody titres against Japanese Encephalitis Virus. 2014.

13. Di Gennaro, A., et al., Serum Neutralization Assay Can Efficiently Replace Plaque Reduction Neutralization Test for Detection and Quantitation of West Nile Virus Antibodies in Human and Animal Serum Samples. Clinical and Vaccine Immunology, 2014. 21(10): p. 1460–1462.

14. Davis, E.H., et al., Evaluation of Whatman FTA cards for the preservation of yellow fever virus RNA for use in molecular diagnostics. PLoS Negl Trop Dis, 2022. 16(6): p. e0010487.

15. Wolff, H.L., et al., Yellow fever neutralization tests carried out on blood samples collected on filter paper strips. Trans R Soc Trop Med Hyg, 1970. 64(4): p. 474.

16. Atama, N.C., et al., Evaluation of the use of alternative sample types for mosquito-borne flavivirus surveillance: Using Usutu virus as a model. One Health, 2022. 15: p. 100456.

17. Iankov, I., et al., Parameters of immunoglobulin extraction from dried blood spot cards and immunoassays for detection of antibody response to pathogens including the novel SARS-CoV-2. J Immunol Methods, 2021. 492: p. 112996.

18. Doornekamp, L., et al., Dried blood spot cards: A reliable sampling method to detect human antibodies against rabies virus. PLoS Negl Trop Dis, 2020. 14(10): p. e0008784.

19. Simoes, M., et al., Standardization, validation, and comparative evaluation of a faster and high-performance test for quantification of yellow fever neutralizing antibodies. Journal of Immunological Methods, 2023. 522.

20. Chowdhury, P.R., et al., Immunogenicity of Yellow Fever Vaccine Coadministered With MenAfriVac in Healthy Infants in Ghana and Mali. Clinical Infectious Diseases, 2015. 61: p. S586–S593.

21. Simoes, M., et al., Evaluation of accuracy and reliability of the plaque reduction neutralization test (PRNT) in detection of yellow fever virus antibodies. Biologicals, 2012. 40(6): p. 399–404.

22. Roehrig, J.T., J. Hombach, and A.D.T. Barrett, Guidelines for plaque-reduction neutralization testing of human antibodies to dengue viruses. Viral Immunology, 2008. 21(2): p. 123–132.

23. Mercier-Delarue, S., et al., Screening test for neutralizing antibodies against yellow fever virus, based on a flavivirus pseudotype. Plos One, 2017. 12(5).

24. Matrosovich, M., et al., New low-viscosity overlay medium for viral plaque assays. Virol J, 2006. 3: p. 63.

25. Ankita Semwal, P.K., Kanika Sharma, Shweta Tandon and Swati Chaudhary, ESTABLISHMENT OF PLAQUE ASSAY METHOD FOR TITRATING YELLOW FEVER VACCINE. 2017. Int. J. of Adv. Res(5): p. 2336–2346.

26. Okba, N.M.A., et al., Serologic Detection of Middle East Respiratory Syndrome Coronavirus Functional Antibodies. Emerg Infect Dis, 2020. 26(5): p. 1024–1027.

27. Wieten, R.W., et al., Comparison of the PRNT and an immune fluorescence assay in yellow fever vaccinees receiving immunosuppressive medication. Vaccine, 2016. 34(10): p. 1247–51.

28. WHO, Guidelines for plaque reduction neutralization testing of human antibodies to dengue viruses. 2007.

29. Staples, J.E., et al., Review of data and knowledge gaps regarding yellow fever vaccine-induced immunity and duration of protection. Npj Vaccines, 2020. 5(1).

30. Coulter, F.J., et al., New Insights Into an Old Vaccine: Potency and Breadth of Neutralizing Antibodies Elicited by Yellow Fever Vaccine 17D Are Boosted by Heterologous Orthoflavivirus Infection. Journal of Infectious Diseases, 2026. 234(2): p. e232–e242.

